# Effect of WASHmobile on Typhoidal *Salmonella* Seroincidence in the Democratic Republic of the Congo: A Randomized Controlled Trial

**DOI:** 10.64898/2026.11.25.26368999

**Authors:** Christine Marie George, Kilee L. Davis, Presence Sanvura, Shubhanshi Trivedi, Jean-Claude Bisimwa, Kelly Endres, Alves Birindwa, Willy Felicien, Jamie Perin, Justin Bengehya, Ghislain Maheshe, Cirhuza Cikomola, Claire Munroe, Alain Mwishingo, Richelle Charles, Daniel T. Leung, Lucien Bisimwa

**Author notes:** **Corresponding Author:** Christine Marie George, PhD, Professor, Department of International Health, Program in Global Disease Epidemiology and Control, Johns Hopkins Bloomberg School of Public Health, 615 N. Wolfe Street, Room E5535, Baltimore, Maryland 21205-2103.

## Abstract

**Background:** Targeted WASH can be a cost-effective approach during outbreaks to reduce the spread of infectious diseases by targeting the highest risk populations. In partnership with the Ministries of Health in the Democratic Republic of the Congo (DRC) and Bangladesh, we developed the WASHmobile program for diarrhea patient households and those in diarrhea outbreak areas. In this study we assessed the impact of WASHmobile on *Salmonella enterica* serovar Typhi (*S*. Typhi) seroincidence in the DRC.

**Methods:** The WASHmobile RCT enrolled diarrhea patient households in Bukavu, DRC. Households were randomized into two arms: single in-person visit for the DRC government’s standard message on oral rehydration solution use and a basic WASH message (standard arm); or this standard message and the WASHmobile program with weekly voice and text messages and quarterly in-person visits (WASHmobile arm). Serum samples from participants were analyzed for immunoglobulin G and immunoglobulin A antibody responses to hemolysin E. A *S*. Typhi infection was defined by a greater than or equal to fourfold rise in HlyE IgA or IgG antibody levels during at least one of the following time intervals during the 12-month surveillance period: baseline to 1-month timepoint, baseline to 6-month timepoint, and 6-month to 12-month timepoint.

**Results:** Seven hundred and two participants were enrolled in this study. A significantly lower odds of an *S*. Typhi infection was observed among children under 5 years during the 12-month surveillance period in the WASHmobile arm compared to the standard arm (Odds Ratio (OR): 0.36 (95% Confidence Interval (CI): 0.13, 0.99)) (7% vs. 12%).

**Conclusion:** The WASHmobile program significantly reduced *S*. Typhi infections during the 12-month program period among children under 5 years of age in the DRC. This is consistent with RCT findings that WASHmobile reduced *Vibrio cholerae* serological responses and diarrhea healthcare facility visits. These findings suggest that the WASHmobile program can be used as a potential approach to reduce *S*. Typhi infections among young children in the DRC.

## Introduction

Typhoid fever caused by *Salmonella enterica* serovar Typhi (*S*. Typhi) is a major cause of morbidity and mortality in low- and middle-income countries (1). *S*. Typhi is spread through fecal-oral transmission, with the greatest burden in areas with inadequate water, sanitation, and hygiene (WASH) infrastructure. The Democratic Republic of the Congo (DRC) has among the highest rates of *S*. Typhi in sub-Saharan Africa (2). WASH interventions can reduce *S*. Typhi infections by interrupting fecal-oral transmission pathways (3). However, delivering sustained WASH services in humanitarian and resource-constrained contexts remains a major challenge globally.

WASH interventions that integrate enteric disease surveillance with delivery of targeted WASH interventions to populations at highest risk present a cost-effective approach to deliver WASH in humanitarian and resource-constrained contexts. Serologic surveillance provides an approach for measuring *S*. Typhi exposure where access to blood culture surveillance is limited (4). Antibody responses to hemolysin E (HlyE), an antigen found in *S*. Typhi and *S*. Paratyphi A and rarely found in other *Salmonella* serovars have been used for enteric fever diagnosis and community serologic surveillance (5-7). Given the rarity of *S*. Paratyphi A in sub-Saharan Africa, population-level HlyE responses in this setting are likely to largely reflect exposure to *S*. Typhi (8-10).

The WASHmobile program integrates healthcare facility enteric disease surveillance with the delivery of WASH mobile health (mHealth) messaging targeted to high-risk populations for enteric diseases through partnerships with the Ministries of Health in the DRC and Bangladesh (11, 12). In this study, we assessed the impact of WASHmobile on *S*. Typhi seroincidence in the DRC.

## The Study

This study was nested within the WASHmobile PICHA7 cluster-randomized controlled trial (RCT) conducted in Bukavu, DRC, from December 22, 2021, to December 20, 2023 (NCT05166850). Each diarrhea patient household was a cluster. Patients with diarrhea were recruited from 115 healthcare facilities. The RCT compared a single in-person healthcare facility visit for delivering the DRC government’s standard message on oral rehydration solution and a basic 5-minute WASH message (standard arm) with the same messages plus WASHmobile (WASHmobile arm). WASHmobile includes a WASH module delivered by a health promoter in a healthcare facility, weekly automated voice and text messages to patient households from a doctor at a local hospital through the engageSPARK platform, and quarterly home visits to reinforce WASH behaviors over 12 months. Serum samples were collected from participants in this sub-study at baseline and 1, 6, and 12 months after enrollment. Sub-study participants were those that were present when blood collection teams conducted household visits at each timepoint. Supplemental Table 1 compares the entire RCT population with those participants in the sub-study. The study protocol for evaluation and intervention activities is published elsewhere (12). We received ethics approval for this study from Johns Hopkins Bloomberg School of Public Health, (Baltimore, Maryland, USA) and Catholic University of Bukavu (Bukavu, DRC).

**Table 1.** Baseline Population Characteristics by Study Arm.

|  | **Standard Message Arm** |  |  | **WASHmobile Arm** |  |  |
|  | **%** | **no.** | **No.** | **%** | **no.** | **No.** |
|---|---|---|---|---|---|---|
| **Characteristic** |  |  |  |  |  |  |
| **All study participants** |  |  | 311 |  |  | 391 |
| **Household members of index diarrhea patients** | 83.6% | 260 | 311 | 84.4% | 330 | 391 |
| **Children aged <5 years** | 32.5% | 101 | 311 | 29.4% | 115 | 391 |
| **Baseline participant age** |  |  |  |  |  |  |
| **Mean ± SD (Min–Max), years** | 13.9 ± 12.7 (0.4–60.7) |  |  | 13.7 ± 12.8 (0.4–71.9) |  |  |
| **0–1 year** | 13.2% | 41 | 311 | 13.6% | 53 | 391 |
| **2–4 years** | 19.3% | 60 | 311 | 15.9% | 62 | 391 |
| **5-14 years** | 30.5% | 95 | 311 | 36.8% | 144 | 391 |
| **≥14 years** | 37.0% | 115 | 311 | 33.8% | 132 | 391 |
| **Sex** |  |  |  |  |  |  |
| **Female** | 57.9% | 180 | 311 | 63.7% | 249 | 391 |
| **Household size** |  |  |  |  |  |  |
| **Mean ± SD (Min–Max)** | 8.0 ± 2.4 (3–16) |  |  | 8.2 ± 2.7 (3–15) |  |  |
| **Household roof type** |  |  |  |  |  |  |
| **Concrete** | 3.2% | 10 | 311 | 4.6% | 18 | 389 |
| **Other** | 96.8% | 301 | 311 | 95.4% | 371 | 389 |
| **Household income** |  |  |  |  |  |  |
| **Yes** | 92.3% | 287 | 311 | 95.8% | 369 | 385 |
| **No** | 7.7% | 24 | 311 | 4.2% | 16 | 385 |
| **Refrigerator ownership** | 2.9% | 9 | 311 | 3.9% | 15 | 389 |
| **At least 1 household member can read and write** | 98.4% | 306 | 311 | 98.2% | 384 | 391 |

Diarrhea patients were randomized 1:1 to study arms using a random number generator in R (version 3.3.0) by an independent study biostatistician. Separate teams conducted intervention and evaluation activities to minimize bias. Serum samples from participants were analyzed for immunoglobulin G (IgG) and immunoglobulin A (IgA) antibody responses to hemolysin E (HlyE), using kinetic enzyme-linked immunosorbent assay (ELISA) according to previously published methods (6).

*S*. Typhi infection was defined by a fourfold or greater rise in HlyE IgA or IgG antibody levels during at least one of the following time intervals during the 12-month surveillance period: baseline to 1-month, 1-month to 6-month, and 6-month to 12-month. *S*. Typhi infection was an exploratory outcome for this RCT.

We analyzed participant data according to their randomized assignment (intention-to-treat), irrespective of their adherence to the assigned intervention. Logistic regression was performed using generalized estimating equations (GEEs) to account for clustering at the household. Models were adjusted for sex, baseline age, and diarrhea patient status. Only individuals ≥6 months were included in the analysis.

We analyzed a total of 2,329 serum samples from 702 participants (311 participants in the standard arm and 391 participants in the WASHmobile arm) (Figure 1). The mean age was 14 years (range: 0.4 - 72), and 31% (216/702) of children were under 5 years of age (Table 1). Sixty-one percent (429/702) of participants were female, and 98% (690/702) of participants resided in a household where at least one person could read and write.

**Figure 1.**
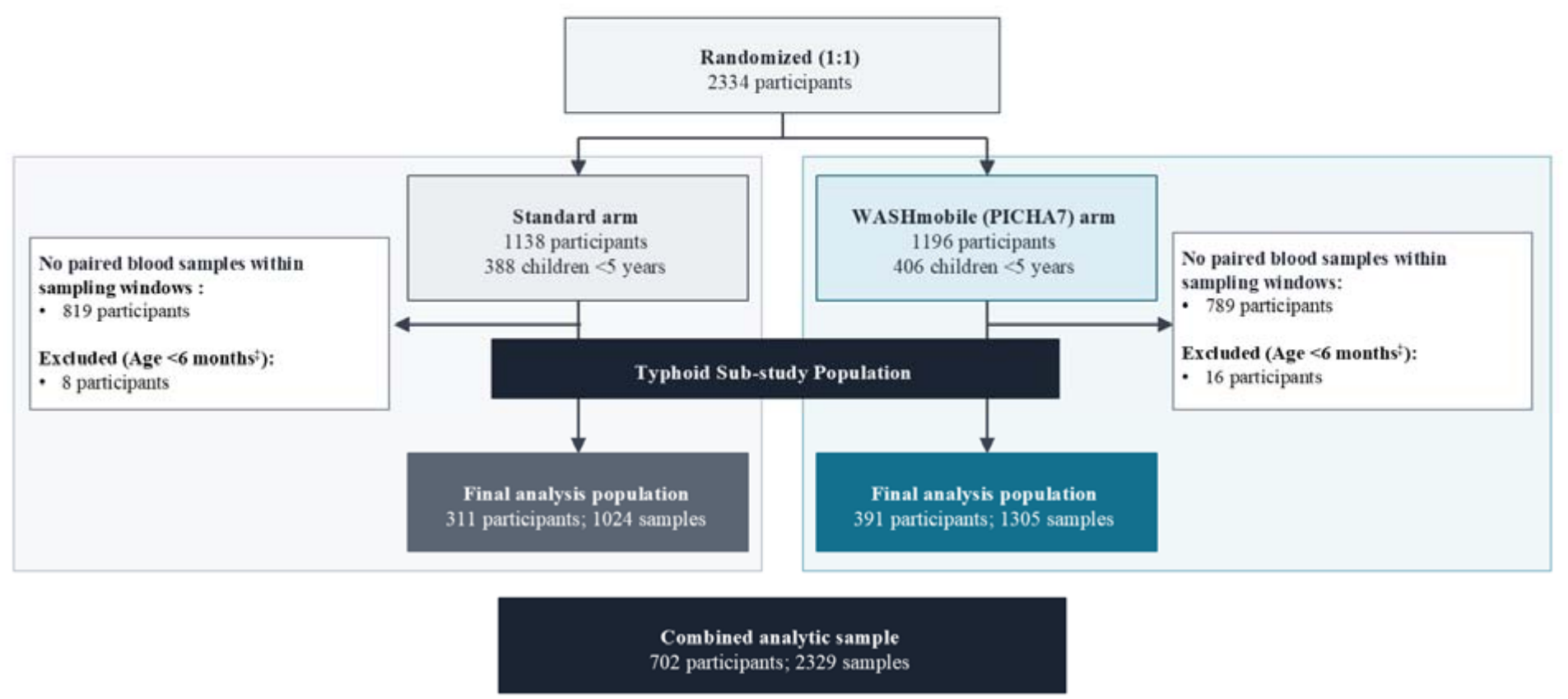
Trial profile and analysis populations for Typhoidal *Salmonella* outcomes. Abbreviation: PICHA7, Preventative Intervention for Cholera for 7 Days.

A significantly lower odds of a *S*. Typhi infection was observed among children under 5 years during the 12-month surveillance period in the WASHmobile arm compared to the standard arm (Odds Ratio (OR): 0.36 (95% Confidence Interval (CI): 0.13, 0.99)) (7% vs. 12%) (Table 2). There were no other differences in *S*. Typhi infections by age strata.

**Table 2.** Effects of the WASHmobile program on Typhoidal *Salmonella* Infection During 12 Month Study Period.

| **Follow-up Age** |  |  |  |  |  |  | **Odds Ratio (OR)<br>(95% Confidence Interval (CI))** |
|---|---|---|---|---|---|---|---|
| **Under 5 Years** | **Standard Arm** |  |  | **WASHmobile Arm** |  |  | **OR (95% CI)** |
| Any Typhoidal *Salmonella* Infection | 12% | 12 | 97 | 7% | 7 | 102 | 0.36 (0.13, 0.99) |
| IgA only | 7% | 7 | 97 | 2% | 2 | 102 | 0.10 (0.01, 0.72) |
| IgG only | 9% | 9 | 97 | 6% | 6 | 102 | 0.41 (0.13, 1.31) |
| **5-14 Years** | **Standard Arm** |  |  | **WASHmobile Arm** |  |  | **OR (95% CI)** |
| Any Typhoidal *Salmonella* Infection | 12% | 13 | 107 | 12% | 19 | 157 | 1.10 (0.44, 2.75) |
| IgA only | 4% | 4 | 107 | 3% | 5 | 157 | 0.81(0.19, 3.41) |
| IgG only | 9% | 10 | 107 | 12% | 19 | 157 | 1.55 (0.56, 4.29) |
| **Over 14 Years** | **Standard Arm** |  |  | **WASHmobile Arm** |  |  | **OR (95% CI)** |
| Any Typhoidal *Salmonella* Infection | 12% | 15 | 123 | 15% | 21 | 144 | 1.23 (0.63, 2.39) |
| IgA only | 7% | 9 | 123 | 6% | 8 | 144 | 1.27 (0.57, 2.85) |
| IgG only | 9% | 11 | 123 | 11% | 16 | 144 | 0.77 (0.27, 2.20) |
| **All Age Groups** | **Standard Arm** |  |  | **WASHmobile Arm** |  |  | **OR (95% CI)** |
| Any Typhoidal *Salmonella* Infection | 13% | 40 | 311 | 12% | 47 | 391 | 0.95 (0.54, 1.67) |
| IgA only | 6% | 20 | 311 | 4% | 15 | 391 | 0.41 (0.13, 1.31) |
| IgG only | 10% | 30 | 311 | 10% | 41 | 391 | 0.55 (0.24, 1.27) |

\*Models adjusted for gender, baseline age, and diarrhea patient status. Only individuals 6 months of age or older were included in the analysis.

## Conclusion

In this RCT, WASHmobile was associated with lower odds of *S*. Typhi infections during the 12-month surveillance period among children under 5 years in the DRC. These findings complement those of the parent RCT and our similar RCT in Bangladesh, which found that WASHmobile reduced *Vibrio cholerae* serologic responses, healthcare facility visits for diarrhea, and stunting among children under 5 years (11, 12). In these trials, WASHmobile also increased handwashing with soap, household water treatment, and stored drinking-water quality. Our findings are consistent with a previous meta-analysis that found WASH behaviors were associated with lower typhoid fever (3). These findings suggest that WASHmobile may be a promising approach to reduce *S*. Typhi infections among young children in the DRC.

Previous studies in Bangladesh, Pakistan, Nepal, and Ghana have observed higher *S*. Typhi seroincidence in children under 5 years of age than among older children and adults, with age-specific seroincidence estimates correlating with patterns observed through clinical blood-culture surveillance (13). These ages specific patterns have also been observed across multiple sites in sub-Saharan Africa (14). However, in our study, *S*. Typhi infections were similar across age strata in the standard arm, with WASHmobile being associated with lower *S*. Typhi infections only among children under 5 years. Children under 5 years of age may spend more time in the household and therefore benefit more from the household-level WASH behaviors promoted by WASHmobile.

This study has some key strengths. First, the randomized design and four serum collection time points allowed us to examine longitudinal serologic responses to *S*. Typhi rather than relying on cross-sectional antibody measurements. Second, the sample size of 702 participants allowed us to perform age-stratified analyses. Our study also has limitations. First, *S*. Typhi infection was an exploratory outcome not a prespecified outcome of the trial. Second, *S*. Typhi infection was defined by a fourfold rise in HlyE IgA or IgG antibody levels rather than symptomatic blood-culture confirmed infection. However, previous research has shown that serologic measurements can be used for surveillance of *S*. Typhi infections, and correlate with seroincidence estimates from clinical blood-culture surveillance (4, 6). Finally, participants were recruited from households of diarrhea patients, therefore, our findings may not be generalizable to the broader community.

The WASHmobile program, which integrates healthcare facility enteric disease surveillance with targeted WASH mHealth messaging, sigificantly lowered *S*. Typhi infections among young children during 12 months in the DRC. These findings highlight the promise of the targeted WASHmobile program for high-risk populations for enteric diseases. Future studies are needed to test the impact of WASHmobile on enteric infections in other contexts globally.

## Data Availability

All data produced in the present study are available upon reasonable request to the authors

## Acknowledgements

We thank the study participants for their support in implementing this study, our funders, and our research officers Raissa Boroto, Freddy Mwambusa, Pacifique Kitumaini, Blessing Muderhwa, Jean Claude Lunyelunye, Feza Rugusha, Gisele Kasanziki, Brigitte Munyerenkana, Jessy Tumsifu, Pascal Kitumaini, Emmanuel Buhendwa, and Julienne Rushago, who played a crucial role in the success of this work.

