## Supplemental File for "Effect of WASHmobile on Typhoidal *Salmonella* Seroincidence in the Democratic Republic of the Congo: A Randomized Controlled Trial"

**Supplemental Table 1. Baseline Population Characteristics by Study Arm**

| | Typhoid Sub-study Standard Message Arm | | | Total RCT Population Standard Message Arm | | | Typhoid Sub-study WASHmobile Arm | | | Total RCT Population WASHmobile Arm | | |
|---|---|---|---|---|---|---|---|---|---|---|---|---|
| | **%** | **no.** | **No.** | **%** | **no.** | **No.** | **%** | **no.** | **No.** | **%** | **no.** | **No.** |
| **Characteristic** | | | | | | | | | | | | |
| **All study participants** | | | 311 | | | 1138 | | | 391 | | | 1196 |
| **Household members of index diarrhea patients** | 83.6% | 260 | 311 | 84.1% | 957 | 1138 | 84.4% | 330 | 391 | 84.9% | 1016 | 1196 |
| **Children aged <5 years** | 32.5% | 101 | 311 | 34.1% | 388 | 1138 | 29.4% | 115 | 391 | 33.9% | 406 | 1196 |
| **Baseline participant age** | | | | | | | | | | | | |
| **Mean ± SD (Min–Max), years** | 13.9 ± 12.7 (0.4–60.7) | | | 13.2 ± 13.3 (0–70.7) | | | 13.7 ± 12.8 (0.4–71.9) | | | 13.6 ± 13.8 (0–78.5) | | |
| **0–1 year** | 13.2% | 41 | 311 | 18.6% | 212 | 1138 | 13.6% | 53 | 391 | 17.8% | 213 | 1196 |
| **2–4 years** | 19.3% | 60 | 311 | 15.5% | 176 | 1138 | 15.9% | 62 | 391 | 16.1% | 193 | 1196 |
| **5-14 years** | 30.5% | 95 | 311 | 38.2% | 435 | 1138 | 36.8% | 144 | 391 | 38.0% | 454 | 1196 |
| **≥14 years** | 37.0% | 115 | 311 | 27.7% | 315 | 1138 | 33.8% | 132 | 391 | 28.1% | 336 | 1196 |
| **Sex** | | | | | | | | | | | | |
| **Female** | 57.9% | 180 | 311 | 58.3% | 663 | 1138 | 63.7% | 249 | 391 | 59.3% | 709 | 1196 |
| **Household size** | | | | | | | | | | | | |
| **Mean ± SD (Min–Max)** | 8.0 ± 2.4 (3-16) | | | 7.2 ± 2.6 (3-16) | | | 8.2 ± 2.7 (3-15) | | | 7.3 ± 2.7 (3-15) | | |
| **Household roof type** | | | | | | | | | | | | |
| **Concrete** | 3.2% | 10 | 311 | 5.5% | 60 | 1100 | 4.6% | 18 | 389 | 5.3% | 61 | 1149 |
| **Other** | 96.8% | 301 | 311 | 94.5% | 1040 | 1100 | 95.4% | 371 | 389 | 94.7% | 1088 | 1149 |
| **Household income** | | | | | | | | | | | | |
| **Yes** | 92.3% | 287 | 311 | 92.0% | 1012 | 1100 | 95.8% | 369 | 385 | 96.6% | 1102 | 1141 |
| **No** | 7.7% | 24 | 311 | 8.0% | 88 | 1100 | 4.2% | 16 | 385 | 3.4% | 39 | 1141 |
| **Refrigerator ownership** | 2.9% | 9 | 311 | 2.7% | 30 | 1100 | 3.9% | 15 | 389 | 4.5% | 52 | 1149 |
| **At least 1 household member can read and write** | 98.4% | 306 | 311 | 98.2% | 1080 | 1100 | 98.2% | 384 | 391 | 98.3% | 1130 | 1149 |
